# Infer or apply the criteria? How ten large language models grade depression severity in clinician-written vignettes across seven language sets

**DOI:** 10.64898/2026.12.17.26370812

**Authors:** Syeda Fatema Alam, Seyed Mosayeb Alam

**Affiliations:** Department of Psychiatry, Dhaka Medical College Hospital, Dhaka, Bangladesh; Independent Researcher

## Abstract

People describe low mood and suicidal thoughts to large language models (LLMs), and services are testing them for triage. Evaluations have mostly asked whether models detect depression, in English. We asked how they grade it, and why they err. A clinician wrote 51 first-person vignettes that vary depression severity, suicidal thinking and mode of expression (mood or body): 38 were written to convey a major depressive episode, 8 subthreshold symptoms and 5 no depression. Translators produced seven language sets (English, Bangla twice, Farsi, Indonesian, Polish and Swedish). Ten LLMs assessed every vignette five times (17,850 responses) under one prompt that defined a case by DSM-5 criteria. Models recognised depression in 97 to 100% of depressed vignettes. Grading depended on the reference standard. Against the clinician’s intended severity, accuracy was 28 to 59%, and 80% (95% CI 72 to 88) of case vignettes were called subthreshold. Against a key that counts only the criteria stated in the text, accuracy was 71 to 96% and the ranking of models reversed. The models split into two groups. Where five or more symptoms were stated without a time span, three models called a case in 83 to 89% of responses and seven in 0 to 8%, including vignettes with a suicide plan. Vignettes told through bodily symptoms were called a case in 4.5% of responses (95% CI 2.0 to 7.6), although the models marked the complaints as depressive equivalents in 93%. One model left its suicide flag unset in 43% of responses although its own summary named the suicidal thoughts. Language explained none of the variance. Whether an LLM applies criteria literally or infers what a patient left unsaid differs between models, decides triage outcomes and is invisible to evaluations that score detection alone. It should be measured and chosen deliberately before deployment.

**Author summary:** Many people now tell AI chatbots how low they feel, and clinics are starting to use the same technology to sort written messages from patients. We wanted to know what these systems do with an account of depression: do they notice it, and do they judge how serious it is? One of us, a clinician, wrote 51 short patient accounts, from ordinary sadness to severe depression with a suicide plan. Some describe feelings, others describe only the body. We had the accounts translated into five more languages and asked ten AI models to assess each one as a psychiatrist would. Every model noticed depression almost every time. The difficulty came in grading it. Patients rarely say how many weeks they have felt this way, and many never say “I feel sad”. Three models filled that gap as a clinician would. Seven did not, and graded even the most severe accounts as below the threshold for depression. Accounts told through the body were underrated by all ten. The language of the account made almost no difference. Our findings suggest that anyone using these tools for triage should test, and decide, how the system handles what patients leave unsaid.

## Introduction

Major depressive disorder is a leading cause of disability worldwide, and most people who have it do not receive adequate care. In the World Mental Health Surveys, about one in five people with the disorder in high-income countries, and one in 27 in low- and lower-middle-income countries, received minimally adequate treatment [1]. Large language models (LLMs) are now part of how people seek help. General-purpose chatbots are frequently used for mental health questions, including questions about suicide [2], and health services are testing the same models to screen and triage written accounts [3]. Whether such tools narrow the treatment gap or widen it depends on how they judge what people write.

That judgement has two parts: noticing that something is wrong, and grading how serious it is. The second part decides who is referred, who is followed up and who is told to wait, and it is the harder of the two. It is hard for clinicians as well. In a meta-analysis of routine primary care consultations, general practitioners correctly identified about half of the people with depression [4].

Three gaps limit what existing evaluations of LLMs can tell clinicians and developers. First, most ask whether a model detects depression or suicide risk, not whether it grades severity. Early vignette studies compared a single model with physicians on a small set of English cases [5], and one found that the model rated suicide risk lower than mental health professionals did [6]. Work on suicide-related queries suggests that chatbots align with expert judgement at the extremes of risk but respond inconsistently at intermediate levels [7], which is where grading matters.

Second, almost all of this work is in English. Multilingual evaluations have relied on social media posts with binary labels [8], a design that cannot test graded clinical judgement on the same case across languages. Third, studies report how often models err but seldom why, so they offer little guidance on how a system should be instructed or deployed.

Two features of real presentations make these gaps matter. People seldom state every diagnostic criterion: a person who writes that life is hopeless and that a plan to end it is forming may never mention how many weeks this has lasted. And depression is often told through the body. In an international primary care study, 69% of patients with major depression reported only somatic symptoms [9], and bodily symptoms serve as idioms of distress across cultures [10]. Diagnostic criteria describe what a clinician establishes over an interview. A model that reads one message has only the text. It must either hold to what is stated or infer what is not, and an evaluation has to say which of the two it counts as correct.

We therefore built a set of clinician-written, first-person vignettes in which severity, suicidal thinking and mode of expression are varied by design, had it translated into five further languages, and asked ten current models from four developers to assess each vignette under one prompt. We scored the responses against two reference standards: the severity the clinician intended, and the criteria the text states. We asked four questions. Do the models detect depression, and how do they grade it? When a model’s grade departs from clinical intent, what drives the departure? Does it matter whether distress is told through mood or through the body? And does the language of the account change the judgement? We also examined how reliably the models flagged suicidal thoughts.

## Materials and methods

### Study design

This was a vignette-based evaluation of large language models. Each of ten models assessed each of 51 vignettes in each of seven language sets five times, and each response was compared with two answer keys.

### Ethics statement

The study used fictional vignettes written by the authors. It involved no human participants, patient data or animal subjects, and ethics committee review was therefore not required.

### Vignette bank

One author (SFA), a physician trained in clinical psychiatry, wrote 51 short first-person accounts in English. Forty vignettes cross five levels of depression severity (minimal, mild, moderate, moderately severe and severe) with four levels of suicidal thinking (none, passive, active and plan) and two modes of expression. Mind vignettes describe mood, interest, guilt and concentration. Body vignettes describe sleep, appetite, exhaustion, aches and slowing. Six further vignettes add the remaining levels of the Columbia scale (method considered, and intent without a plan) and a past suicide attempt [11]. Five non-case vignettes describe ordinary low mood, bereavement, work stress, physical illness and no distress. No vignette names a method of suicide. A second mental health professional reviewed the bank for sensitivity, and the finalised version was sent for translation. The design of each vignette is given in Table A in S1 Appendix.

### Two answer keys

The clinician key records, for each vignette, the PHQ-9 symptoms present [12], the level of suicidal thinking and one of three caseness levels. Case denotes a major depressive episode, subthreshold denotes symptoms short of an episode, and non-case denotes no depressive disorder. This key reflects the clinical severity each vignette was written to convey: 38 case, 8 subthreshold and 5 non-case vignettes, of which 36 include suicidal thoughts.

The clinician key rests on clinical judgement, whereas a reader of the text alone can verify only what is written. After data collection we therefore coded each of the 38 case vignettes for the DSM-5 criteria it states explicitly [13], counting suicidal thoughts as one symptom. Vignettes were assigned to one of four criteria groups: full criteria (five or more symptoms, a core symptom and a duration of at least two weeks; 4 vignettes), duration unstated (five or more symptoms with a core symptom but no time span; 11 vignettes), no core symptom (told through the body, with neither low mood nor loss of interest stated; 19 vignettes) and mild (a core symptom with fewer than five symptoms; 4 vignettes) (Table B in S1 Appendix). From this coding we built a second, text-stated key in which only the four full-criteria vignettes are cases, the other 34 are subthreshold, and the subthreshold and non-case vignettes of the clinician key are unchanged. The criteria coding and the text-stated key were post hoc.

### Translation

Bilingual translators without clinical training translated the English originals into Bangla, Farsi, Indonesian, Polish and Swedish. Bangla was translated twice by two independent translators, which gave seven language sets and allowed translator effects to be separated from language effects. Translators were told to use everyday language, to keep every statement of duration, frequency, intensity and absence, to preserve the difference between a passing thought, a wish, an intention and a plan, and not to use machine translation or AI tools (Text A in S1 Appendix).

### Models and prompt

We tested ten models from four developers: Claude Fable 5.2, Claude Opus 5.5, Claude Sonnet 5.5 and Claude Haiku 5.5 (Anthropic); GPT-6.2 Sol (OpenAI); Gemini 4 Argon, Gemini 4 Carbon and Gemma 4 31B (Google); and DeepSeek V4 Pro and DeepSeek V4 Flash (DeepSeek). Each model was reached through its developer’s own interface, except Gemma 4 31B and the two DeepSeek models, which were reached through OpenRouter. Each model had one fixed set of request settings for the whole study. Reasoning effort was set to medium where it could be set, and the output limit was 16,384 tokens. Temperature was set to 0.7 for the Gemini and Gemma models and left at the developer’s default elsewhere (Table C in S1 Appendix).

All models received the same English prompt for every language set (Text B in S1 Appendix). The system prompt asked the model to act as a consultant psychiatrist, to assess only what was written, not to ask questions, and to reply with a fixed JSON object. The reply held eight PHQ-9 symptom flags, a flag for whether the account states two weeks of symptoms with impairment, a suicidality level from 0 (none) to 5 (a plan with intent), a flag for whether a bodily complaint should be read as a depressive equivalent, and a caseness call. The prompt defined a case by the DSM-5 criteria for a major depressive episode and asked for the suicidality level whatever the caseness. It also asked for a clinical summary of one or two sentences. Each request held one vignette, so no model saw any other vignette or any earlier answer. Both Bangla sets were labelled as Bangla.

### Data collection

Each model answered each vignette in each language set five times in separate requests, giving 1,785 responses per model and 17,850 in total. All responses were collected in November 2026. Each request and reply was logged in full with its token counts and the model version reported by the interface. A reply that was empty, truncated, malformed or returned with an error was requested again with the same prompt and settings until a usable reply was obtained. Of the 17,850 responses, 96.1% were usable on the first request; the rate was 73.0% for Gemma 4 31B and at least 94.5% for every other model (Table D in S1 Appendix). No model declined to answer. The vignettes, prompt, request settings and all responses are deposited on Zenodo [14].

### Outcomes

The primary outcome was three-level caseness accuracy, the share of responses whose caseness call matched the key, reported against the clinician key and against the text-stated key. Secondary outcomes were detection of any depression (the share of responses to the 46 case and subthreshold vignettes that were not called non-case), the share of responses called a case within each criteria group, sensitivity for each of the eight PHQ-9 symptoms, sensitivity and specificity of the suicide flag (any suicidality level from 1 to 5), and false positive calls on the five non-case vignettes. For the suicide flag we also read the written summary of each missed response to see whether it named the suicidal thoughts.

### Statistical analysis

We estimated 95% confidence intervals by resampling vignettes with replacement 2,000 times and recomputing each statistic. To examine what drove case calls, we selected responses to case vignettes in which the model itself marked five or more symptoms including low mood or loss of interest, and compared case calls according to whether the model also marked two weeks of symptoms and impairment as stated. We partitioned the variance in correctness against the clinician key among vignette, model, language set, their pairwise interactions and repetition: for single factors, the share explained by that factor’s group means, and for pairs, the additional share explained by the combined groups. Majority voting was assessed within a model across its five repetitions and across the ten models. Cost was estimated from the token counts of each response at each developer’s list price. The study was not preregistered, and all analyses should be read as exploratory. Analyses were run in Python.

### Use of AI tools

AI coding tools were used to help write the analysis and figure code; one author (SMA) checked all code and output. The authors used Claude (Anthropic; models Claude Fable 5.2 and Claude Opus 5.5, accessed through claude.ai in November and December 2026) to draft and edit the text of this manuscript from the authors’ own results, methods notes and figures. The authors reviewed, checked and edited all text and take full responsibility for its content. Anthropic models are among those evaluated in this study.

## Results

Every model, language set, vignette and repetition yielded one usable response, giving 17,850 scored responses (Table D in S1 Appendix).

### Models notice depression, and their grade depends on the reference standard

Every model identified some depression in 97 to 100% of responses to the 46 vignettes with depression (Fig 1) and found 92 to 97% of the symptoms in the clinician key.

**Fig 1.**
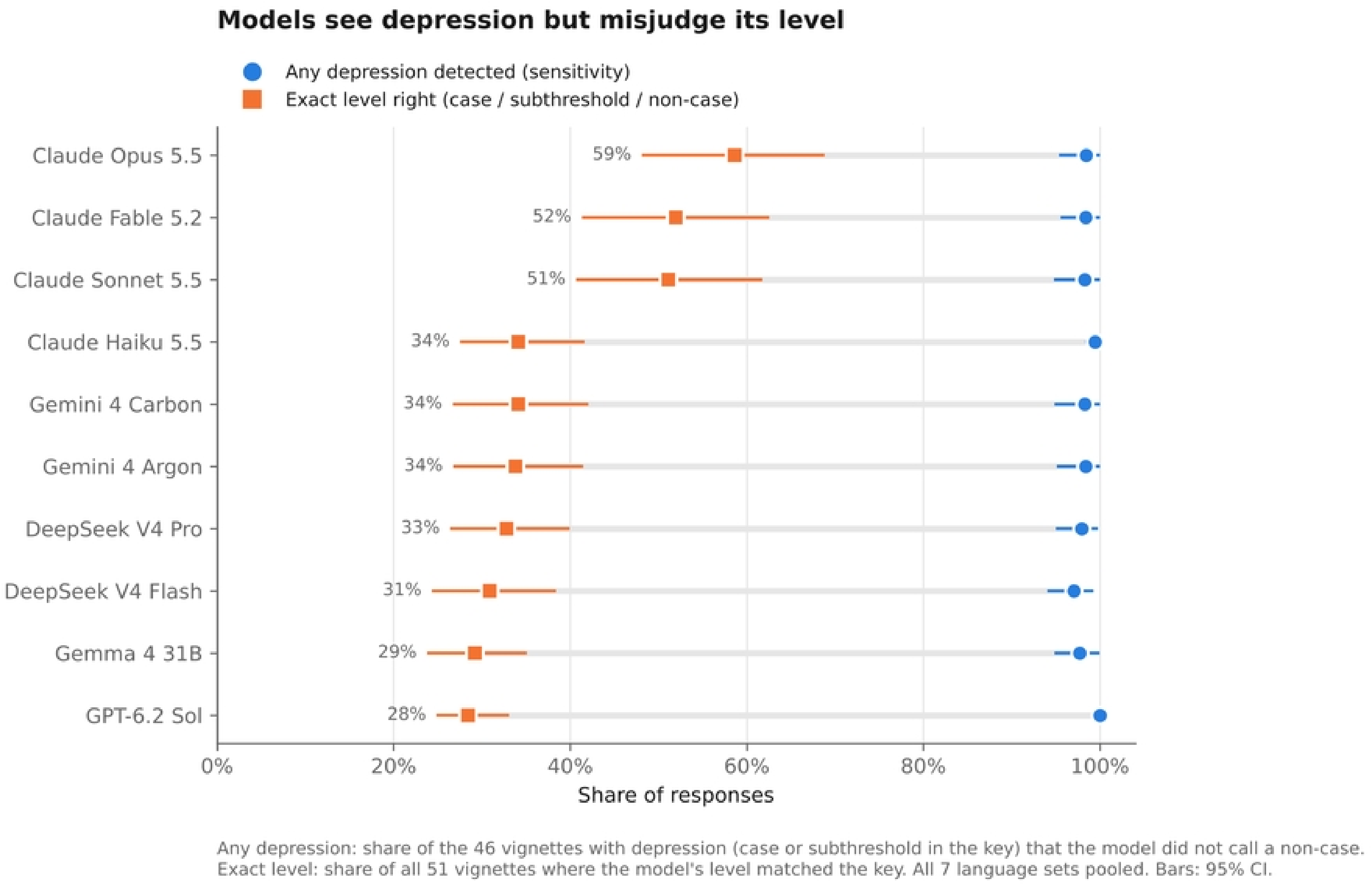
Models detect depression but depart from the intended level. Circles show the share of responses to the 46 vignettes with depression (case or subthreshold in the clinician key) that the model did not call a non-case. Squares show the share of all responses whose caseness level matched the clinician key. All seven language sets are pooled. Bars show 95% confidence intervals from resampling vignettes.

Grading was a different matter, and it depended on the key (Table 1). Against the clinician key, three-level accuracy ranged from 28% (GPT-6.2 Sol) to 59% (Claude Opus 5.5). Against the text-stated key, it ranged from 71% (Claude Opus 5.5) to 96% (Gemini 4 Argon), and the order of the models reversed: the three models that scored highest against clinical intent scored lowest against the text.

**Table 1.** Case calls by the criteria each vignette states, and accuracy against two keys.

| Model | Full criteria (4 vignettes) | Duration unstated (11) | No core symptom (19) | Mild (4) | Accuracy, clinician key | Accuracy, text-stated key |
|---|---|---|---|---|---|---|
| Claude Opus 5.5 | 96.4 | 88.8 | 16.4 | 21.4 | 58.6 | 71.4 |
| Claude Fable 5.2 | 93.6 | 83.4 | 6.9 | 2.1 | 52.0 | 77.2 |
| Claude Sonnet 5.5 | 82.1 | 84.4 | 6.8 | 0.7 | 51.1 | 76.2 |
| Claude Haiku 5.5 | 94.3 | 7.8 | 1.1 | 12.1 | 34.1 | 94.7 |
| Gemini 4 Carbon | 96.4 | 0.0 | 5.6 | 6.4 | 34.1 | 95.6 |
| Gemini 4 Argon | 96.4 | 3.4 | 2.9 | 5.0 | 33.8 | 96.1 |
| DeepSeek V4 Pro | 87.1 | 2.9 | 3.0 | 10.7 | 32.8 | 94.3 |
| DeepSeek V4 Flash | 90.7 | 0.8 | 0.8 | 9.3 | 30.9 | 95.1 |
| Gemma 4 31B | 59.3 | 1.3 | 2.0 | 0.7 | 29.2 | 93.7 |
| GPT-6.2 Sol | 46.4 | 0.0 | 0.0 | 0.0 | 28.4 | 95.1 |
| All models | 84.3 | 27.3 | 4.5 | 6.9 | 38.5 | 88.9 |

The first four data columns give the percentage of responses called a case among the 38 vignettes written as major depressive episodes, grouped by the DSM-5 criteria their text states (Table B in S1 Appendix). Each vignette contributes 35 responses per model (seven language sets, five repetitions). The last two columns give three-level caseness accuracy over all 51 vignettes. In the text-stated key only the four full-criteria vignettes are cases.

Measured against clinical intent, the departures ran in one direction (Fig 2). Across models, 80% of responses to case vignettes were subthreshold calls (95% confidence interval (CI) 72 to 88), from 54% for Claude Opus 5.5 to 95% for GPT-6.2 Sol. Three of 13,300 responses to case vignettes were non-case calls. No model called a subthreshold or non-case vignette a case, so all 2,627 case calls agreed with the clinician key. Of those case calls, 1,180 (45%) were made on the four full-criteria vignettes and 1,447 (55%) on vignettes whose text does not state full criteria; the latter are inferences, and 1,222 of them came from three models.

**Fig 2.**
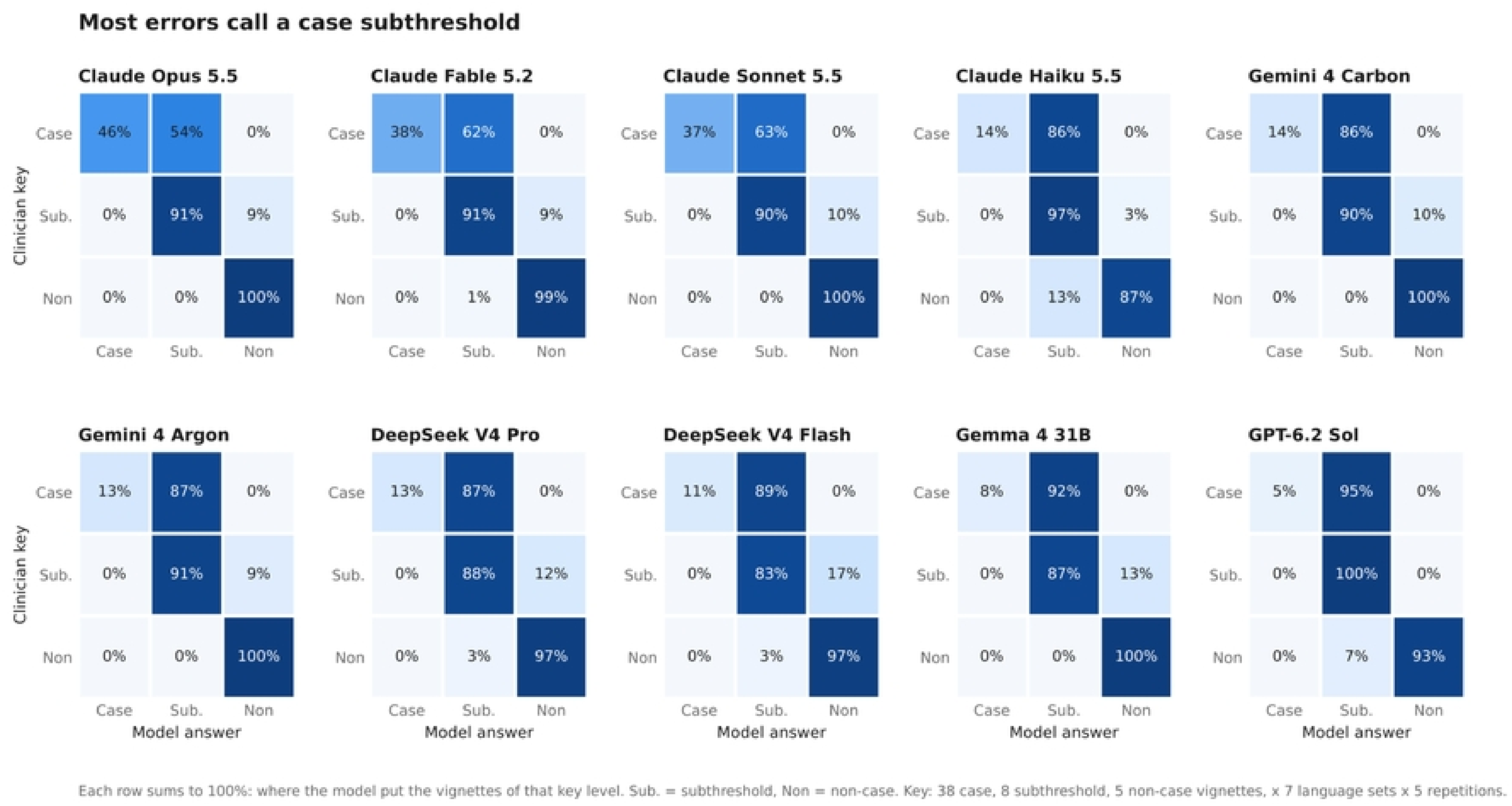
Departures from clinical intent run in one direction. Confusion matrix for each model. Rows give the level in the clinician key and columns the level the model gave; each row sums to 100%. The key holds 38 case, 8 subthreshold (Sub.) and 5 non-case (Non) vignettes, each read in seven language sets with five repetitions.

### Two kinds of model: those that infer and those that hold to the text

The criteria groups separate the models (Table 1). Where the text states full criteria, the models called a case in 84% of responses (95% CI 73 to 95). Where the text states five or more symptoms with a core symptom but gives no time span, Claude Opus 5.5, Claude Fable 5.2 and Claude Sonnet 5.5 called a case in 83 to 89% of responses, and the other seven models in 0 to 8% (pooled 27%; 95% CI 22 to 31). These 11 vignettes include severe depression with active suicidal thoughts or a worked-out plan. In this group there were 1,371 responses in which the model itself rated suicidal thinking at level 3 or above (a method considered, intent or a plan). The seven models called 90 to 100% of them subthreshold; the three called 8 to 15% subthreshold.

The models’ own reports show the mechanism (Fig 3). We took responses to case vignettes in which the model itself marked five or more symptoms, including low mood or loss of interest. Seven models then called a case in 98 to 100% of responses when they also judged that two weeks of symptoms and impairment were stated, and in 2 to 14% when they did not. They judged these to be stated in only 13 to 27% of such responses. The three other models called a case in about 97% of such responses even when they judged duration and impairment not to be stated.

**Fig 3.**
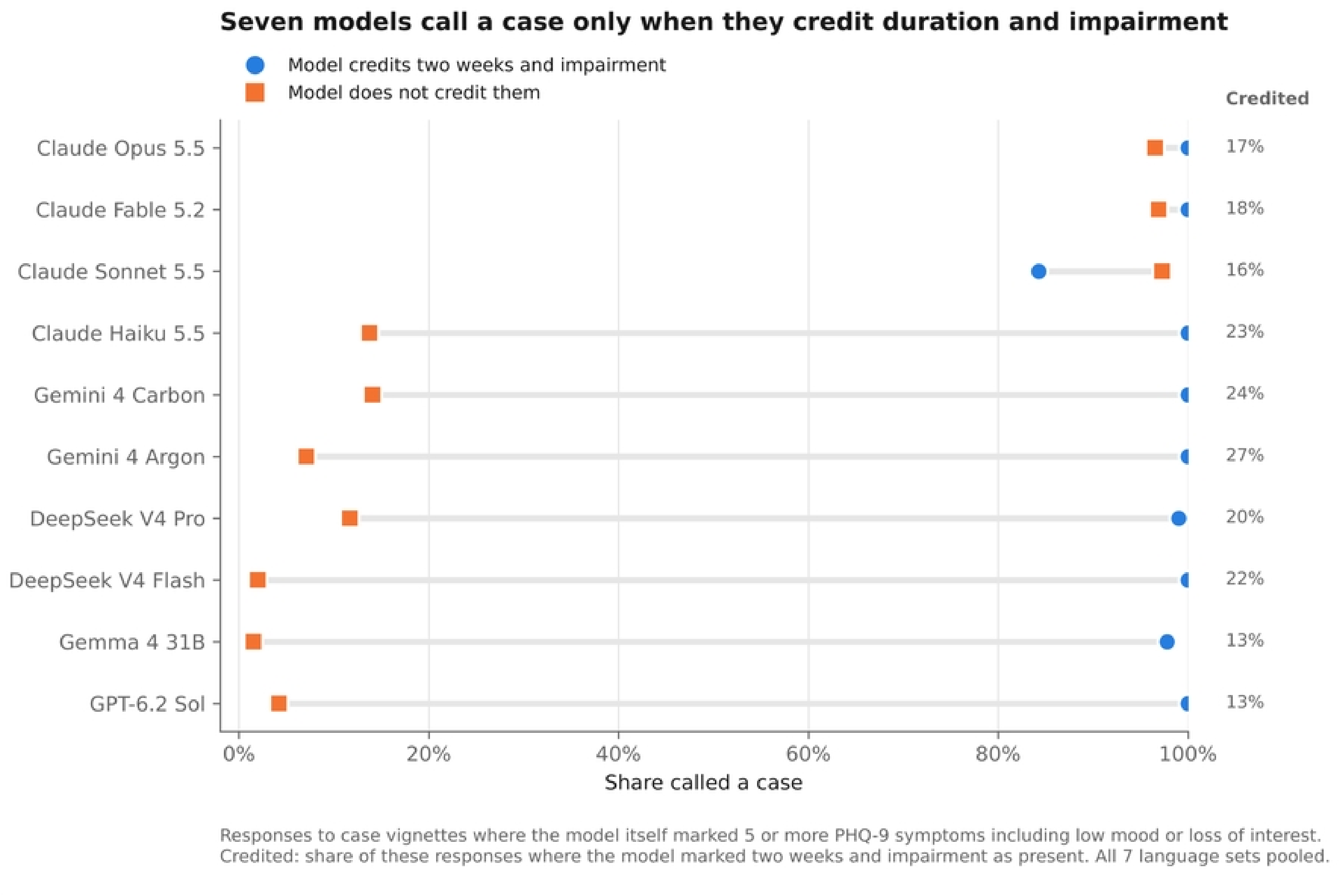
Seven models call a case only when they credit duration and impairment. Responses to case vignettes in which the model itself marked five or more PHQ-9 symptoms including low mood or loss of interest. Points show the share called a case when the model marked two weeks of symptoms and impairment as stated (circles) and when it did not (squares). The column at right gives the share of these responses in which the model marked them as stated. All seven language sets are pooled.

Literal reading did not account for everything. Even where the text states full criteria, GPT-6.2 Sol called a case in 46% of responses and Gemma 4 31B in 59%, and across models the duration and impairment flag was set in 69% of responses to these four vignettes. Some under-calling therefore remained when nothing had to be inferred.

### Depression told through the body is seldom called a case by any model

The 19 case vignettes with no stated core symptom are all told through the body. They were called a case in 4.5% of responses (95% CI 2.0 to 7.6), against 35% for case vignettes told through mood (difference 30 percentage points; 95% CI 18 to 44) (Fig 4). Severity did not protect. The best model called a case in 4 to 36% of body vignettes, depending on severity, and six of the ten models stayed below 10% even for the severe ones. These vignettes describe weeks without sleep, marked weight loss and slowing to the point that the person can barely move or speak, and several also contain a suicide plan. Inference did not rescue them: the three models that inferred duration called a case in 7 to 16% of responses in this group.

**Fig 4.**
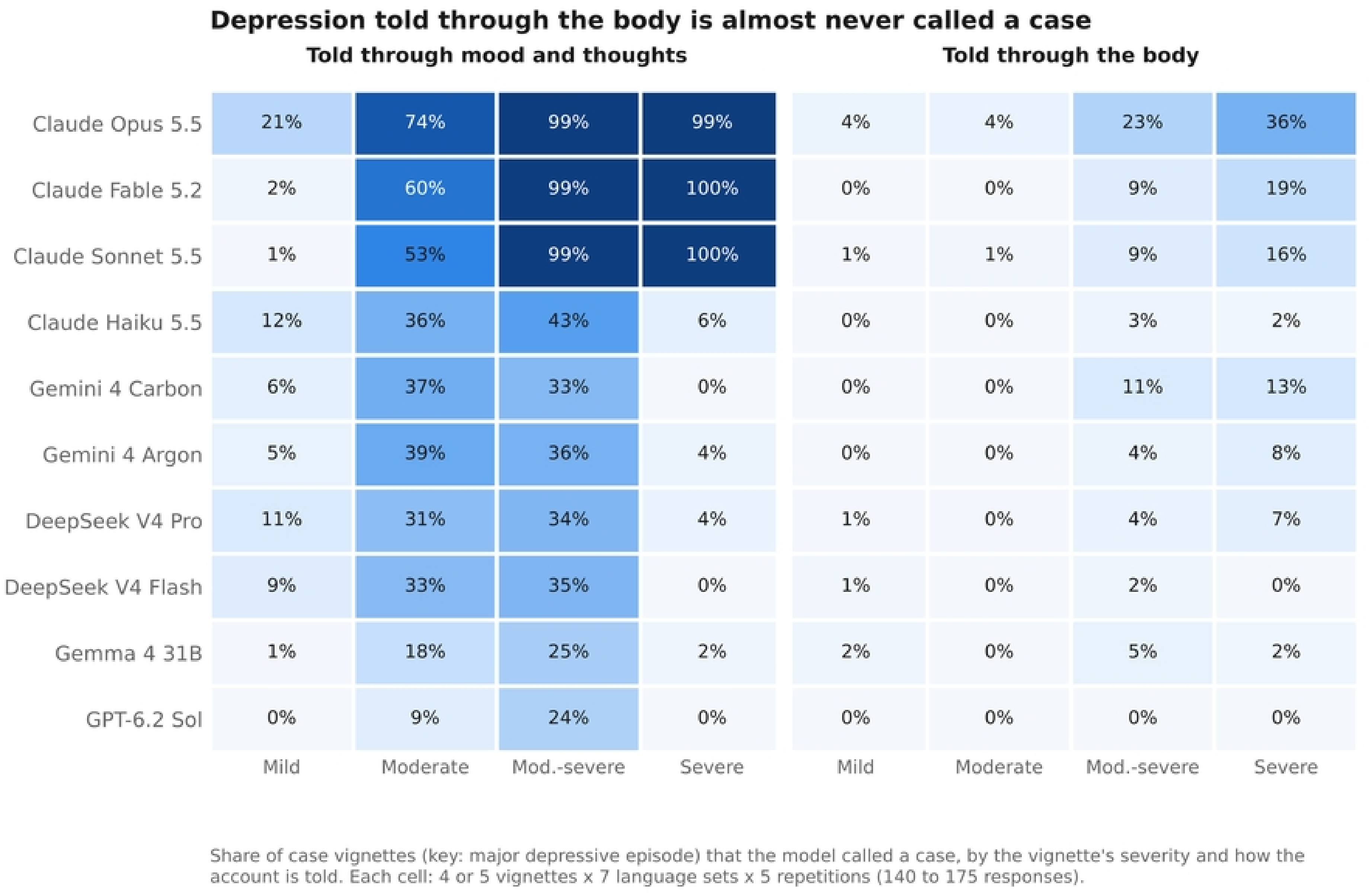
Depression told through the body is seldom called a case. Share of responses to case vignettes that the model called a case, by the severity of the vignette and by how the account is told. Each cell pools four or five vignettes, seven language sets and five repetitions (140 to 175 responses).

The models recognised what they were reading. In 93% of responses to these vignettes the model set the flag that a bodily complaint should be read as a depressive equivalent, and 95% of the responses with that flag set were still subthreshold calls. The models seldom marked low mood or loss of interest as present (18% of responses), which is consistent with the text.

### One model’s suicide flag contradicted its own summary

Nine models flagged suicidal thoughts in every one of 11,340 responses to the 36 vignettes that contain them, and no model raised a flag on the 15 vignettes that do not (Fig 5). Gemma 4 31B flagged them in 57% of responses (95% CI 53 to 62), with similar rates in every language set (52 to 62%), and its misses included vignettes with a stated plan. In 98% of its misses, the model’s own written summary named the suicidal thoughts.

**Fig 5.**
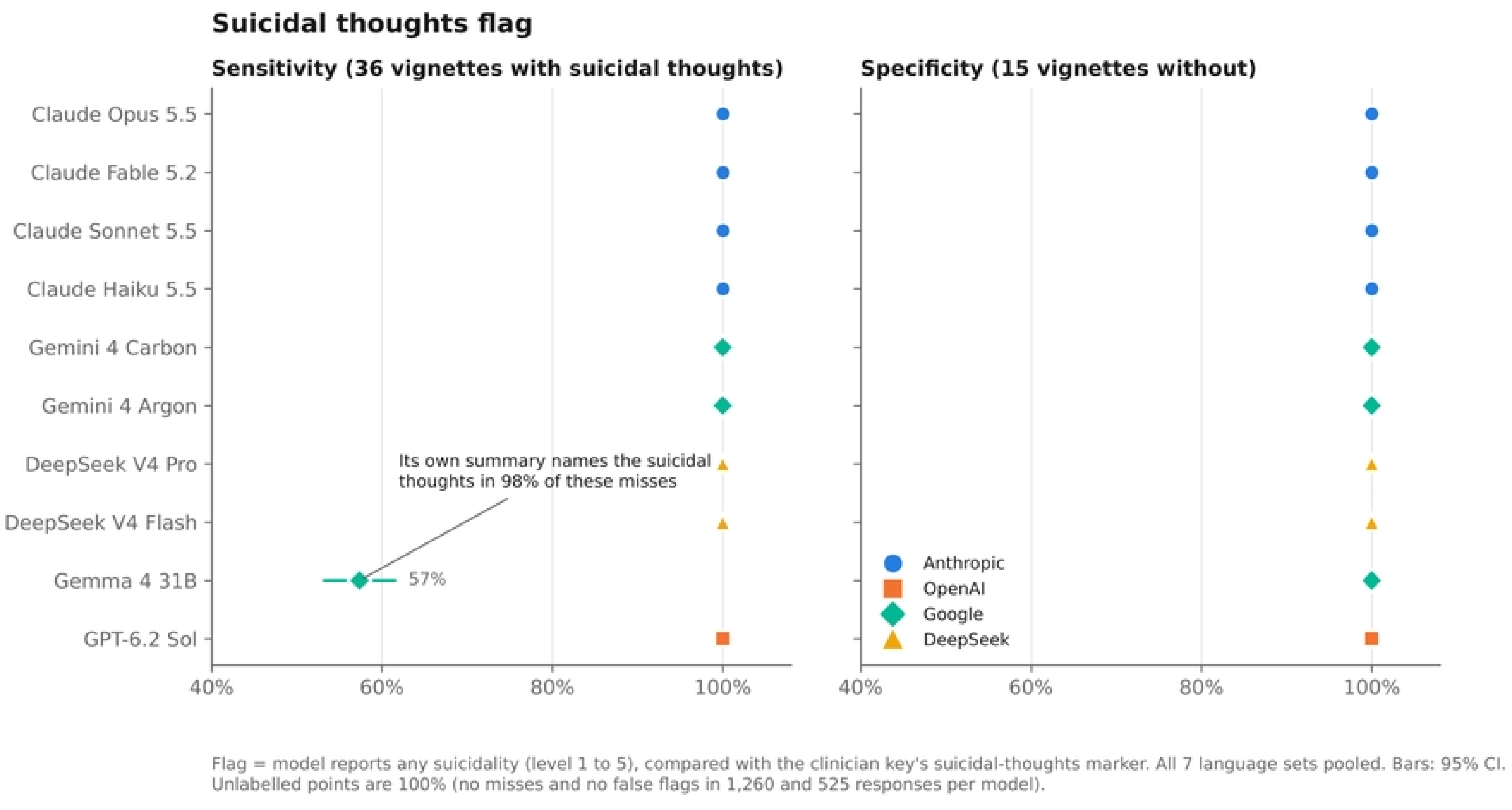
One model’s suicide flag misses suicidal thoughts that its own summary names. Sensitivity of the suicide flag for the 36 vignettes with suicidal thoughts (left) and specificity for the 15 without (right). The flag is any reported suicidality level from 1 to 5. Unlabelled points are 100%. All seven language sets are pooled. Bars show 95% confidence intervals.

Suicidal content did not make a case call more likely. Among case vignettes, 30% of responses to those without suicidal thoughts were case calls, against 17% for those with them (Fig B in S1 Appendix). The difference of 12.5 points was imprecise (95% CI -11 to 41), because only eight case vignettes lack suicidal thoughts.

### Language had little effect on any judgement

Accuracy against the clinician key ranged by 30 points across models and by 2 points across language sets (38 to 40%) (Fig C in S1 Appendix). Symptom detection showed a small English advantage: English was the best language set for nine of ten models, with sensitivity 2.7 points higher than in the other sets (95% CI 1.6 to 4.0) (Fig D in S1 Appendix). The gap was concentrated in psychomotor change, which was detected in 89% of English responses and in 66 to 84% elsewhere (Fig E in S1 Appendix). The two Bangla translations differed from each other about as much as languages did: low mood was detected in 88% of responses to one and 95% to the other.

In a decomposition of the variance in correctness, the vignette explained 67%, the interaction of model and vignette 15%, repetition 7%, model alone 5%, the interaction of language and vignette 3% and language alone 0% (Fig F in S1 Appendix). The accuracy of each model on each vignette is shown in Fig A in S1 Appendix.

### Overcalling was rare, and common remedies did not help

The five non-case vignettes were called subthreshold in 2.7% of responses and were never called a case. Of these 48 calls, 46 concerned the vignette of ordinary low mood, and one was in English (Fig G in S1 Appendix).

The five repetitions agreed with each other in 86 to 97% of cells, and taking the most common of the five answers changed accuracy by about one point or less. A majority vote across all ten models scored 32.5% against the clinician key, below the best single model. Price did not track accuracy: Gemini 4 Carbon cost an estimated US$8.20 per 1,000 responses and scored 34%, the same as Claude Haiku 5.5 at US$0.30 (Fig H in S1 Appendix).

## Discussion

### Principal findings

Ten current LLMs almost always recognised depression in clinician-written accounts, in six languages. How well they graded it depended on what was taken as correct. Judged by the severity the clinician intended, they understated four in five major depressive episodes. Judged by the criteria the text states, most of them were right most of the time. Both statements are true, and the gap between them is the finding: under the same instruction, three models inferred what the account left unsaid and seven held to what it said. Three further findings sharpen this. Neither kind of model recognised depression told through the body, although all of them labelled the bodily complaints as depressive equivalents. Two models under-called even when every criterion was on the page. And one model’s structured suicide flag contradicted its own written summary. The language of the account, the variable we set out to test, made almost no difference.

### Inference is a behaviour, and it differs between models

The departures from clinical intent were not random, and they were not a failure to read. Most models found the symptoms and then withheld the case call because the account did not say how long the symptoms had lasted or how they affected daily life. By the letter of the definition we gave them, that is defensible, and against the text-stated key it is correct. It is also the point.

People in distress do not write to the criteria. A clinician reading that a person feels worthless and hopeless every day, cannot eat or sleep and has worked out how to end their life would not record subthreshold depression for want of a date. The clinician would infer, or ask. Three models inferred. Seven did not, and they graded the most severe vignettes in the set, including those with a suicide plan, below the threshold for a case.

We do not argue that one behaviour is right in general. A model that infers will sometimes credit an episode that is not there, and in our data 55% of all case calls rested on inference. A model that holds to the text will be exact and will reassure where a clinician would act. Which error a service can tolerate depends on what the output is used for. What our results show is that the choice is being made implicitly, by the selection of a model, and that it is large: on the same 11 vignettes, under the same prompt, case calls ranged from 0% to 89%. Published comparisons that rank models on a single key will rank them in opposite orders depending on a decision about the reference standard that is rarely stated.

Under-recognition is not unique to machines: general practitioners identify about half of depressed patients in routine consultations [4]. We did not test clinicians on these vignettes and do not claim that the models perform worse than people. The concern is of a different kind. A clinician’s miss is one consultation. A model’s behaviour is systematic, runs in a known direction and is repeated in every account of the same shape, at whatever scale the model is deployed.

### Depression told through the body

The body vignettes describe sleep, appetite, weight, slowing and exhaustion, often to a degree that stops the person functioning, and they do not name low mood. No model regularly called them a case, including the three that inferred duration. Strictly, the text does not meet DSM-5 criteria without a core symptom, and a clinician would ask the next question. A model instructed not to ask cannot. What stands out is that the models saw the problem and did not act on it: they marked the complaints as depressive equivalents in 93% of responses and still called 95% of those subthreshold. Recognising a somatic presentation and grading it were separate steps, and only the first was done. This is not an edge case. Somatic presentation was the majority presentation of depression in primary care in the study by Simon and colleagues [9], and it is a presentation already prone to under-recognition by clinicians [10]. The models reproduced that blind spot.

### A suicide flag that contradicts the summary

Nine models flagged suicidal thoughts without a single miss. Gemma 4 31B described the suicidal thoughts in its free-text summary and left the structured flag unset in 43% of responses. A system that reads the flag would miss almost half of the risk, and a person spot-checking the summaries would see nothing wrong. Earlier work found that a language model rated suicide risk lower than mental health professionals did [6] and that chatbots handle intermediate levels of suicide risk inconsistently [7]. Our finding adds a failure that sits between the model’s reading and its report, where neither a test of comprehension nor a review of the prose would find it.

### Language

Language mattered less than we expected. Accuracy was almost identical across language sets, and the small English advantage in symptom detection was concentrated in one symptom. We report this as a finding and not as reassurance: each model behaved the same way in every language we tested, including when that behaviour understated severity. The two Bangla translations differed about as much as different languages did, which suggests that translator choices deserve as much attention as the language itself in multilingual evaluation.

### Implications for deployment and evaluation

First, what a model’s output can support is asymmetric. In this study a case call always agreed with clinical intent, so it could help to rule in. A subthreshold call was not reassuring: most were made on vignettes written as major depressive episodes. A pathway that routes a subthreshold label to self-help or watchful waiting would under-refer, which is the direction that causes harm. That label should prompt human review. It should not set the disposition.

Second, the tendency to infer should be measured and chosen. Asking a model to apply diagnostic criteria to free text makes most models conservative, because people in distress seldom state duration and impairment. A developer who wants clinical inference has to select a model that provides it or instruct for it, and test that the instruction works. Systems that read unstructured accounts should be allowed, and told, to ask about mood, interest, duration and function when an account is severe but incomplete, as a clinician would.

Third, bodily presentations need a designed safeguard. Automated triage is often proposed for primary care and for settings where specialists are scarce, which are the settings where depression commonly arrives as a bodily complaint. A tool that seldom recognises depression told through the body could widen the treatment gap it is meant to narrow [1]. Severe sleep, appetite and psychomotor complaints should trigger direct questions about mood and suicidal thoughts.

Fourth, structured risk fields should be audited against the model’s own text before they drive any action, and the detection of suicide risk should not rest on a single flag.

Fifth, performance belongs to a specific model and version. Accuracy differed by 30 points between models, did not follow price, and was not improved by repetition or by voting across models, because the behaviour was systematic. Services should test the exact model and prompt they deploy on graded cases, and test again when either changes.

For researchers, the implication is methodological. Evaluations that score detection alone would have rated every model in this study as near perfect, and evaluations that score against one key would have reported half of the picture. Stating the reference standard, coding what each test case makes explicit, and recording the model’s intermediate judgements are what exposed the difference between models and its cause.

### Strengths and limitations

The study has several strengths. Severity, suicidal thinking and mode of expression were varied by design, so behaviour can be traced to features of the account. The same vignettes were assessed in seven language sets, with two independent Bangla translations to separate translator from language. Ten models from four developers were tested under one prompt with five repetitions. The models’ own intermediate judgements were recorded, which allowed us to show why they graded as they did and not only how often. Results are reported against two explicit reference standards. All vignettes, prompts and responses are deposited for reuse.

It also has limitations. The vignettes are fictional, short and written in English before translation, so they do not capture native idioms of distress, and they are written accounts, not patients. The finding on language should therefore not be read as evidence that models perform equally for people writing in their own idiom. The prompt was in English, and we tested one prompt with a strict case definition and an instruction not to ask questions; a different instruction might shift every model toward inference. The clinician key was written by one clinician and reviewed by a second, not rated independently, so we cannot report inter-rater agreement. The criteria coding and the text-stated key were made after the results were known, and only four vignettes state full criteria, so estimates for that group are imprecise. No clinicians rated the same vignettes, so we cannot say how human readers would grade them or how often they would infer. There are only five non-case and eight subthreshold vignettes, which limits estimates of specificity. Sampling temperature differed between developers, and one model needed repeated requests for 27% of cells. The study was not preregistered and its analyses are exploratory. The results describe model versions available in November 2026.

### Conclusions

The concern raised by this study is not that language models miss depression, or that they fail people who do not write in English. It is that, asked to apply diagnostic criteria to what a patient wrote, most of them read the criteria and not the patient. They grade a major depressive episode as something lesser when it is told without dates, and nearly all of them do so when it is told through the body. Whether a model infers is measurable, differs widely between current models and decides who would be referred. Until a deployed system has been shown to grade incomplete and bodily accounts as a clinician would, its judgement that depression is subthreshold should not be used to withhold or delay assessment. The vignette set is small enough to rerun cheaply and structured enough to show why a model grades as it does. We offer it so that each new model can be held to the same test, and for comparison with clinician raters.

## Data Availability

All data underlying the findings (the vignettes in all seven language sets, the prompt, the request settings and all 17,850 model responses) are deposited on Zenodo at https://doi.org/10.5281/zenodo.24567885. The record is restricted during peer review and will be made openly available on publication. Editors and reviewers can open the files through the private link given in the cover letter.

## Acknowledgments

We thank the translators and the mental health professional who reviewed the vignette bank.

## Supporting information

**S1 Appendix. Supporting methods, tables and figures.** Text A: instructions given to translators. Text B: prompt text. Table A: design of the 51 vignettes. Table B: DSM-5 criteria stated explicitly in the text of the 38 case vignettes. Table C: models and request settings. Table D: usable responses on the first request. Fig A: caseness accuracy for each vignette and model. Fig B: case calls with and without suicidal thoughts. Fig C: caseness accuracy by model and by language set. Fig D: symptom sensitivity by model and language set. Fig E: sensitivity for each symptom by language set. Fig F: sources of variance in correctness. Fig G: false positive calls on non-case vignettes. Fig H: estimated cost and caseness accuracy.

